# Zero-Shot Fall Detection With a Vision-Language Model for Camera-Based Monitoring: A Retrospective Benchmark on Three Public Video Datasets

**DOI:** 10.64898/2026.12.21.26371192

**Authors:** Sunny Cui, Aryaman Darda, Julie Ngoc Thai, Edward Tran, Narayan Schuetz, Tiange Xiang, Adam Sun, Thomas Varkey, Ehsan Adeli, Karen L. Fortuna

**Author notes:** **Corresponding Author:** Sunny Cui, BA, Stanford Translational AI Lab, Stanford University, 291 Campus Drive, Stanford, CA 94305 United States.

## Abstract

Vision-based fall detection is dominated by supervised models that require labeled fall video from each new care setting and are evaluated on the dataset used for training, with false-alarm rates on ordinary activity rarely reported. We tested whether a pretrained vision-language model, specified only by a natural-language prompt and given no task-specific training, can detect falls in short video clips. Across 360 clips from three public RGB datasets (GMDCSA-24, UR Fall Detection, Le2i/IMViA), one model under one fixed prompt reached a sensitivity of 0.99 and a specificity of 0.98, missing 2 falls and raising 3 false alarms, with consistent performance across datasets differing in camera, actors, and lighting. All five errors fell on the boundary between a genuine fall and a deliberate descent. Because the detector is specified by a prompt rather than trained weights, this suggests a route to fall monitoring needing no labeled falls from the deployment setting.

## Introduction

Falls are a leading cause of injury, hospitalization, death, and loss of independence in older adults, accounting for about 3 million emergency department visits each year in the United States, with direct medical costs estimated at 50 billion dollars annually ^1,2^. Beyond the immediate injury, an unwitnessed fall in which the person remains on the floor for an extended period (a long lie) is independently associated with worse outcomes ^3^, so the clinical value lies in rapid, automatic detection; this has long been a goal of ambient assisted-living research. Camera-based approaches are attractive because a single inexpensive RGB sensor (a standard color video camera) can cover a room without body-worn devices. The dominant paradigm, however, is supervised: a deep model is trained on a specific benchmark, and this carries two practical costs that headline accuracy figures tend to obscure.

The first cost is data. Supervised systems require labeled fall video for each new setting, and falls are rare, sensitive, and expensive to record, so the field has converged on a small number of staged datasets. The second cost is evaluation. Reported accuracies on these datasets are almost always in-distribution, with the same dataset used for training and testing and frequently with subject-level or sequence-level cross-validation, so the numbers describe interpolation within a benchmark rather than transfer to a new environment, and models that score highly in this setting can degrade sharply when deployed under different cameras, lighting, or populations ^4^. Cross-dataset generalization and the rate of false alarms on ordinary daily activity are rarely measured, even though false alarms are a primary determinant of whether an always-on monitor is usable in practice.

Pretrained vision-language models (VLM) may offer a different operating point. These models couple a visual encoder to a large language model and are trained on internet-scale image, video, and text corpora, which gives them two properties that supervised fall detectors lack: broad visual coverage of human poses, environments, and motion beyond the scope of any single benchmark, and instruction following, the capacity to execute a task specified in natural language rather than learned from labeled examples. Recent VLMs additionally accept sampled video directly and can return structured, machine-parseable output, which makes them usable as a detection component inside a monitoring pipeline rather than only as a conversational tool. A VLM can be given a short clip and a natural-language definition of a fall, and asked to return a structured verdict, using no additional training data from the target domain. In effect, the specification of the detector moves from a labeled dataset to a prompt, which changes the cost structure of adapting the system to a new setting. This motivates a direct empirical question: how well does an off-the-shelf VLM perform on established fall-detection benchmarks with no training?

This paper addresses that question for an eldercare-monitoring pipeline that uses VLM video-analysis, evaluated as a standalone, reproducible benchmark. The work makes three contributions. First, it reports a zero-shot VLM fall-detection benchmark on three public RGB datasets (GMDCSA-24, URFD, and Le2i/IMViA) using a single model and a single fixed prompt with no training or fine-tuning; to our knowledge this is the first binary, clip-level zero-shot evaluation on these datasets (see Comparison With Prior Work). Second, it reports an explicit ADL false-positive analysis, treating non-fall activity as the negative control. Third, it evaluates one configuration across three datasets and reports per-dataset and pooled performance.

### Vision-Language Models and Zero-Shot Video Understanding

The approach evaluated here uses a general vision-language model (VLM) as a zero-shot video classifier, prompted in natural language rather than trained on task labels. VLMs have been benchmarked zero-shot on video understanding and on safety- and anomaly-oriented recognition, where performance has been shown to vary widely across models ^16,17^. Fall detection has recently entered this literature: a later revision of OmniFall ^4^ reports zero-shot multimodal-LLM baselines on a staged suite that includes Le2i and GMDCSA-24, but under a multi-class, segment-level protocol in which such models confuse the sustained fallen state with ordinary lying and reach only modest fall F1. To our knowledge the present study is the first binary, clip-level zero-shot evaluation on these datasets.

## Results

### Fall Detection Performance

The zero-shot pipeline (fall_adl_v1, clip-level, threshold 0.5) was evaluated on 360 labeled clips (208 fall, 152 ADL) across the three datasets. Table 2 reports per-dataset and pooled performance, and Table 3 gives the confusion-matrix counts.

Overall, the pipeline detects falls with a sensitivity of 0.99 while maintaining a specificity of 0.98 and a precision of 0.99. Across all 360 clips, 2 falls were missed and 3 non-fall clips were flagged (Figure 2). Performance is consistent across the three datasets: sensitivity ranges from 0.9873 (GMDCSA-24) to 1.0000 (URFD), specificity from 0.9750 to 1.0000, and per-dataset F1 from 0.9811 to 0.9949 (Figure 3).

**Table 1.** Dataset characteristics (scored clips). For Le2i, 60 additional clips lacked usable fall annotations and were excluded from scoring.

| **Dataset** | **Clips** | **Fall** | **ADL/non-fall** | **Video (min)** | **Modality** |
|---|---|---|---|---|---|
| GMDCSA-24 | 160 | 79 | 81 | 21.5 | RGB |
| URFD | 70 | 30 | 40 | 6.7 | RGB (from RGB frames) |
| Le2i/IMViA | 130 | 99 | 31 | 28.4 | RGB |
| Total | 360 | 208 | 152 | 56.6 | RGB |

**Table 2.** Fall-detection performance (per dataset and overall), primary threshold 0.5. All metrics are computed against dataset ground-truth labels.

| **Dataset** | **Sens.** | **Spec.** | **PPV** | **NPV** | **F1** | **Acc.** |
|---|---|---|---|---|---|---|
| GMDCSA-24 | 0.9873 | 0.9753 | 0.9750 | 0.9875 | 0.9811 | 0.9813 |
| URFD | 1.0000 | 0.9750 | 0.9677 | 1.0000 | 0.9836 | 0.9857 |
| Le2i/IMViA | 0.9899 | 1.0000 | 1.0000 | 0.9688 | 0.9949 | 0.9923 |
| Overall | 0.9904 | 0.9803 | 0.9856 | 0.9868 | 0.9880 | 0.9861 |

**Table 3.** Confusion-matrix counts (threshold 0.5). Across 360 clips: 2 missed falls (FN) and 3 false alarms (FP).

| **Dataset** | **TP** | **FP** | **TN** | **FN** |
|---|---|---|---|---|
| GMDCSA-24 | 78 | 2 | 79 | 1 |
| URFD | 30 | 1 | 39 | 0 |
| Le2i/IMViA | 98 | 0 | 31 | 1 |
| Overall | 206 | 3 | 149 | 2 |

**Figure 1.**
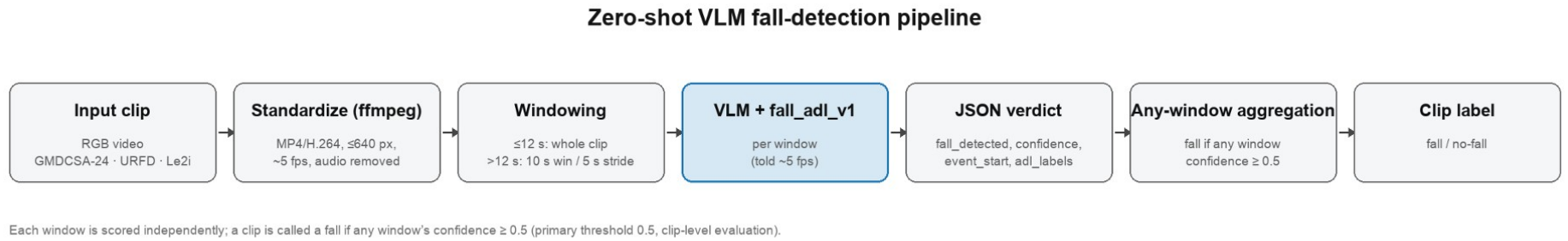
Overview of the zero-shot fall-detection pipeline: each RGB clip is standardized, split into windows, scored independently by the VLM under the fall_adl_v1 prompt, and aggregated to a clip-level label (a clip is called a fall if any window’s confidence ≥ 0.5).

**Figure 2.**
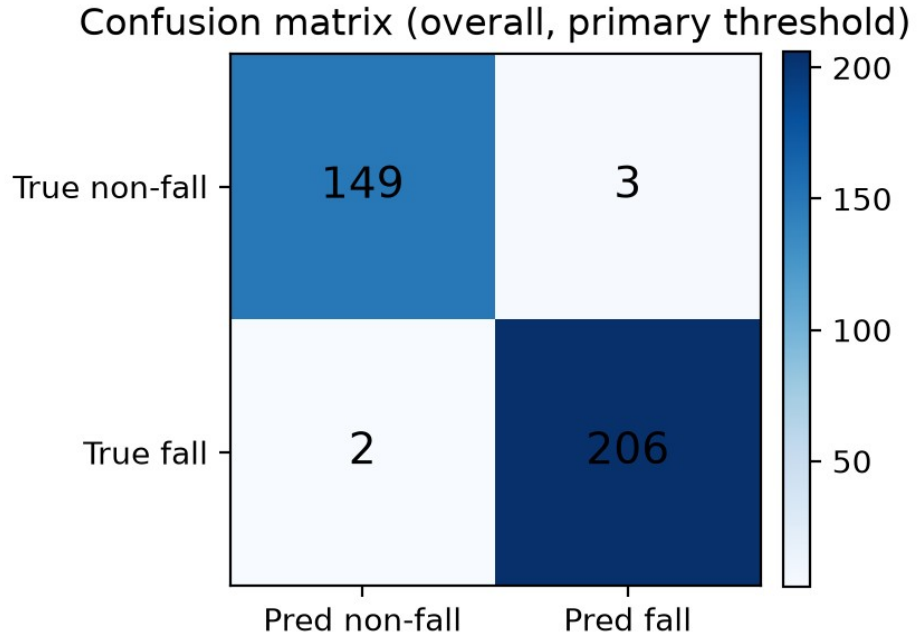
Overall confusion matrix at the primary threshold (0.5), pooled across all 360 clips.

**Figure 3.**
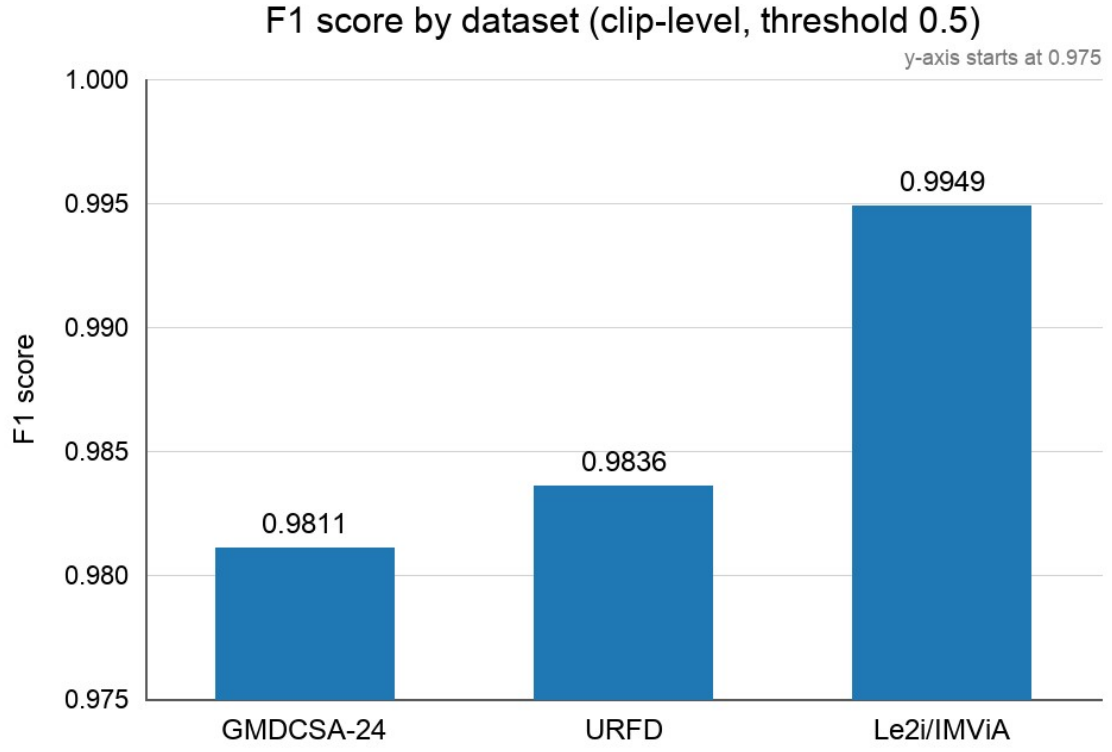
F1 score by dataset (clip-level, threshold 0.5). The y-axis starts at 0.975 to make the small differences between datasets visible.

### Error and False-Positive Analysis

Both error types were rare (3 false positives and 2 false negatives over 360 clips) and concentrated at the boundary between a genuine fall and a deliberate descent to the floor or furniture, where the task definition is least clear-cut. Table 4 lists the five misclassified clips with the model’s summarized explanation.

**Table 4.** The five misclassified clips in the combined evaluation, with the model’s summarized explanation. FP denotes an ADL clip flagged as a fall; FN denotes a fall that was missed.

| **Clip ID** | **Dataset** | **Type** | **Model's summarized explanation** |
|---|---|---|---|
| gmdcsa24_0052 | GMDCSA-24 | FP | Bent forward and dropped to the floor within about one second, then remained seated |
| gmdcsa24_0093 | GMDCSA-24 | FP | Dropped from a crouched posture to seated on the floor within about one second |
| urfd_adl_033 | URFD | FP | Abrupt loss of balance, catches himself, and remains on the floor |
| gmdcsa24_0108 | GMDCSA-24 | FN | Already on the floor performing a controlled leg and bridge exercise, with no uncontrolled descent |
| le2i_video_073 | Le2i | FN | Deliberately gets onto an exercise mat, performs floor movement, then stands |

The three false positives (gmdcsa24_0052, gmdcsa24_0093, urfd_adl_033) are ADL clips containing an abrupt, uncontrolled-looking descent: the person drops rapidly to the floor and remains down, which is kinematically close to a real fall and matches the prompt’s definition of a rapid loss of balance ending down, even though the dataset labels the clip as ADL. The two false negatives (gmdcsa24_0108, le2i_video_073) are falls in which the recorded movement appeared controlled and deliberate, for example a person already performing a floor exercise or deliberately getting onto a mat, with no visible loss of balance; because the prompt explicitly excludes slow, controlled lowering, these clips are read as ADL. All five residual errors lie on the controlled-versus-uncontrolled-descent boundary; because the dataset labels are treated as ground truth and are not re-adjudicated, boundary clips of this kind set a practical ceiling on agreement. For traceability, urfd_adl_033 corresponds to the source sequence urfd/adl-33-cam0-rgb and le2i_video_073 to le2i/Home_01/Videos/video ^11^.avi; the GMDCSA-24 clips follow the Subject N/{Fall,ADL}/NN.mp4 structure of the released dataset.

## Discussion

### Principal Findings

Applied zero-shot to 360 clips from three public RGB benchmarks, a single off-the-shelf vision-language model under one fixed prompt detected falls with a sensitivity of 0.99 and a specificity of 0.98, missing 2 falls and raising 3 false alarms. Accuracy was consistent across the three datasets despite differences in camera, actors, rooms, and lighting, and no dataset-specific training was used at any point. The false-alarm count on ADL clips, which is reported here as a primary quantity rather than as a by-product of balanced splits, is the result most relevant to continuous monitoring. All 5 residual errors fell on the boundary between a genuine fall and a deliberate descent, indicating that the remaining gap is largely definitional rather than perceptual.

### Comparison With Prior Work

#### UR Fall Detection Dataset

URFD was introduced by Kwolek and Kepski ^5^ and contains 70 sequences (30 fall, 40 ADL) from five subjects, recorded with Kinect cameras and an accelerometer; RGB and depth frames are provided. A three-stream spatio-temporal graph convolutional network operating on extracted skeletons reports an overall accuracy of 98.97 percent on URFD ^6^. DeepFall ^7^ takes a different approach, formulating fall detection as unsupervised anomaly detection with a spatio-temporal convolutional autoencoder trained only on normal activity; it operates on depth video and reports a frame-to-window ROC-AUC of approximately 0.89 to 0.91, making it the closest prior analog to a label-free baseline. A lightweight pose-based detector built on MoveNet ^8^ reports an accuracy of 0.797 on URFD (sensitivity 0.917, specificity 0.725). A transfer-learning model using AlexNet features and an SVM reports 96.43 percent on URFD but operates on accelerometer signals rather than vision ^9^, so it is not comparable to an RGB method.

#### Le2i/IMViA Dataset

The Le2i dataset originates with Charfi et al. ^10^, who combined spatio-temporal descriptors with SVM and AdaBoost classifiers; it comprises staged falls and ADL recorded from a single fixed camera at 25 fps across four environments. A multi-stream 3D convolutional network with fusion reports 99.03 percent accuracy on Le2i under cross-validation ^11^. A skeletal graph convolutional network with data augmentation and inference-time aggregation reports 99.81 percent accuracy and 100 percent specificity ^12^. The three-stream spatio-temporal GCN of ^6^ reports 99.68 percent overall accuracy on Le2i. A real-time skeleton-based model combining temporal convolutional networks and a transformer encoder reports 97.01 percent^13^.

#### GMDCSA-24 Dataset

GMDCSA-24 is a 2024 data descriptor providing 160 RGB clips (79 fall, 81 ADL) from four actors recorded with a single laptop camera across three home settings; the descriptor reports no baseline detection metrics ^14^. The few reported numbers come from follow-on work by the dataset authors. A transfer-learning 3D CNN (C3D pretrained on Sports-1M) with a linear SVM reports 97.8 percent accuracy (sensitivity 96.26, specificity 100) averaged over five splits ^15^. The MoveNet pose detector reports 0.9375 across accuracy, sensitivity, specificity, precision, and F1 ^8^, although on a smaller subset than the full release. The same temporal-convolution and transformer encoder model reports 92.99 percent on GMDCSA-24 ^13^.

Two distinctions matter when reading Table 5. First, the methods most comparable to a zero-shot system are training-free, since they apply a general model with no dataset-specific training. An off-the-shelf pose detector reports 0.797 accuracy on URFD and 0.9375 on GMDCSA-24 ^8^, and an unsupervised depth autoencoder reports a ROC-AUC of approximately 0.89 to 0.91 ^7^. The present pipeline substantially improves on the accuracy of these methods while remaining training-free. Second, the higher accuracies of approximately 97 to 99 percent are obtained by supervised models trained and tested on the same dataset. This setting has well-known limitations as a measure of deployment performance: it requires labeled fall video for each setting, which is rare, sensitive, and costly to collect ^4,7^; and it evaluates held-out data drawn from the same cameras, actors, and rooms used in training, so it measures interpolation rather than transfer, and models that score highly in-distribution can degrade sharply under domain shift ^4^. Several of these figures are also macro-averaged across classes, which the dominant ADL class can inflate, or measured at a different granularity or modality, so the supervised, in-distribution numbers are treated as context rather than a like-for-like baseline.

**Table 5.** Prior published results on the three datasets, separated into training-free methods (top) and supervised, in-distribution methods (bottom). The latter are trained and tested on the same dataset and are not directly comparable to the present zero-shot results; paradigm, modality, and granularity also differ across rows.

| **Study (method)** | **Dataset(s)** | **Modality** | **Reported metric** |
|---|---|---|---|
| ***Training-free / off-the-shelf (no dataset-specific training)*** |  |  |  |
| MoveNet pose detector [8] | URFD; GMDCSA-24 | RGB to pose | URFD acc 0.797; GMDCSA-24 acc 0.9375 |
| DeepFall autoencoder [7] | URFD (depth) | Unsupervised, depth | ROC-AUC approx. 0.89 to 0.91 |
| This work | GMDCSA-24; URFD; Le2i | RGB | sens 0.99, spec 0.98, F1 0.99, acc 0.99 |
| ***Supervised, in-distribution (trained and tested on the same dataset)*** |  |  |  |
| Three-stream ST-GCN [6] | URFD; Le2i | RGB to pose | URFD 98.97%; Le2i 99.68% (macro) |
| Multi-stream 3D CNN, fusion [11] | Le2i | RGB | acc 99.03% |
| Skeletal GCN, augmentation [12] | Le2i | RGB to pose | acc 99.81%, spec 100% |
| TCN + transformer encoder [13] | Le2i; GMDCSA-24 | RGB to pose | Le2i 97.01%; GMDCSA-24 92.99% |
| TL C3D + SVM [15] | GMDCSA-24 | RGB | acc 97.8%, spec 100% |
| AlexNet + SVM [9] | URFD | Accelerometer (not vision) | acc 96.43% |

### Clinical and Real-World Applications

In deployment, the pipeline is intended for continuous monitoring of a room from a single fixed RGB camera with caregivers alerted to detected events. Because the detector is specified by a natural-language prompt rather than trained weights, it can be applied in a new home or care setting without collecting or labeling falls there, and the same pipeline extends to other acute safety events, such as wandering or prolonged immobility, by revising the prompt alone. The operating point measured here is favorable for this use: high sensitivity limits missed falls, which matters because a prolonged time on the floor after a fall (i.e., a long lie) is associated with worse outcomes ^3^, while a low false-alarm rate limits the alert burden on caregivers and the alarm fatigue that can erode trust in an always-on monitor. These data could also be shared with the patient’s healthcare team, who could provide education and counseling on fall prevention at home or in a residential care facility. This allows for improved time from fall to alarm potentially preventing significant disability, post fall injury for being on the ground immobilized for a period of time, and death.

The most natural setting for this tool is a nursing home or independent-living facility, where residents are largely independent but at increased risk of falls with injury. There, automated detection could be used to ensure that patients can be evaluated emergently to prevent long term injury, rhabdomyolysis, or worse, death. Secondarily, this tool can be utilized as a safeguard to allow earlier reintegration back into the home environment. Once a patient has had a fall with injuries, many families become overly concerned that if the patient were to have another fall, no one would be there to help rescue them. Studies have shown that independent living is associated with higher levels of happiness, decreased mortality and morbidity rates, and increased life span ^18–20^. Therefore, in providing such tools to the patients and their families, there is an increased likelihood of the patients experiencing those benefits.

Three considerations frame the translation of these benchmark results into practice. The first is prevalence. The evaluated datasets contain falls in roughly half of the clips, whereas in continuous monitoring a fall is a rare event set against many hours of ordinary activity; under such base rates the positive predictive value observed here would drop substantially, and the operationally meaningful quantity becomes the false-alarm rate per camera-day. The specificity measured here (3 false alarms across 152 ADL clips) is encouraging but does not by itself establish that rate, which should be a primary endpoint of any prospective study. The second is the incumbent alternative. Standard-of-care detection relies largely on wearable pendants and personal emergency response systems, which fail in a characteristic way: the device is not worn (at night or when bathing, circumstances in which many falls occur) or is not activated after the fall. An ambient camera requires no adherence from the resident, which is the strongest practical argument for this modality. The third is privacy. Continuous RGB video in bedrooms and bathrooms is the dominant adoption barrier for camera-based monitoring; acceptable deployments will likely require explicit consent, processing at or near the device so that raw video does not leave the room, and retention limited to detected events. A pipeline that transmits short clips to a hosted model must be assessed against these constraints, and privacy-preserving configurations should be evaluated alongside accuracy.

A prospective study in the target population, older adults in home or residential care with spontaneous rather than staged falls, is therefore the natural next step, with sensitivity, false alarms per camera-day, alert latency, per-clip inference cost, and caregiver response burden as the outcomes of interest.

## Limitations

This study evaluates technical performance on public video benchmarks. The datasets are staged or semi-staged performances by mostly younger volunteers in controlled rooms, so the results may not transfer to spontaneous falls or to the older target population. Fall and ADL are defined differently across the three datasets, so pooled metrics combine non-identical labeling conventions, and some datasets contain few clips, which widens confidence intervals.

Results are for a single model at one point in time under one fixed prompt and windowing configuration; a different model, prompt, or window size could shift the numbers, and closed models complicate exact reproduction. Because all three datasets have been publicly distributed for years and the model’s training corpus is not disclosed, prior exposure to benchmark frames, clips, or derived artifacts cannot be excluded. Zero-shot therefore describes the absence of dataset-specific training or fine-tuning in this study, not verified absence of these data from pretraining. Continuous monitoring with a hosted model also carries a recurring per-clip token cost and a dependence on network availability, neither of which is measured here. Finally, although high sensitivity limits missed falls, false alarms could add to caregiver burden and lead caregivers to restrict a patient’s mobility to prevent falls, particularly in a skilled nursing or residential care facility.

## Future Directions

Because the residual errors cluster at the fall-versus-deliberate-descent boundary (Error and False-Positive Analysis), the most direct lever for further improvement is the precision of the prompt around descent dynamics rather than additional training data; a few-shot prompt containing labeled examples of falls and non-falls may sharpen this boundary and is a natural next step.

## Conclusions

Applied zero-shot, an off-the-shelf vision-language model detected falls across three public RGB benchmarks without any dataset-specific training. Performance was at or near the level of supervised models trained on each benchmark, and every residual error lay on the boundary between a genuine fall and a deliberate descent, suggesting that the remaining gap is definitional as much as perceptual. This positions prompt-specified, training-free detection as a practical complement to supervised fall detectors, with prospective evaluation in the target population, under realistic fall prevalence and the privacy constraints outlined in Clinical and Real-World Applications, as the necessary next step.

## Methods

### Study Design

This is a retrospective, dataset-based technical validation of an existing VLM video-monitoring pipeline; no model training or fine-tuning was performed. The task is treated as zero-shot binary classification of a short RGB video clip: a vision-language model receives a clip together with a fixed natural-language prompt that defines a fall, and returns a structured verdict consisting of a binary fall decision and a confidence value in [0, 1], with a clip predicted fall-positive when its confidence meets a fixed threshold. Three properties define the setting. No training or fine-tuning is performed, so the entire labeled set serves as the evaluation set; only RGB video is used, with depth, accelerometer, and skeleton modalities discarded; and ADL (non-fall) clips are scored as the negative class, which permits a direct false-alarm analysis rather than specificity on balanced splits alone. The model, prompt (fall_adl_v1), and threshold (0.5) are fixed in advance, so the evaluation reflects one fixed configuration rather than a search over configurations.

### Datasets

All three are public benchmarks of human falls and activities of daily living. Only RGB video is used; depth, accelerometer, skeleton, and other modalities were excluded. Table 1 summarizes the scored composition of each dataset.

GMDCSA-24 is organized as Subject N/{Fall,ADL}/NN.mp4 and recorded at 30 fps (1280×720 or 640×480) from four actors with a single webcam across home settings under day and night lighting ^14^; a binary label is derived from the Fall or ADL folder, and the dataset deliberately includes fall-like ADL such as lying down and floor exercises, which exercises the boundary between the two classes. URFD provides 70 sequences (30 falls recorded with two cameras and 40 ADL) at 30 fps; only the RGB frames are used, with each ordered sequence re-encoded to MP4 and re-timed from the 30 fps capture rate to the analysis frame rate, and labels derive from the fall and adl sequence prefixes. The Le2i dataset was recorded with a single fixed camera across four environments (Home, Coffee room, Office, Lecture room), with each video accompanied by an annotation file marking the fall interval; a clip is labeled fall-positive when its annotation contains a non-zero fall interval and non-fall otherwise. The 60 excluded clips are the entire Office (33 clips) and Lecture-room (27 clips) environments, which the Kaggle Le2i mirror distributes without annotation files and whose filenames do not disambiguate falls from ADL, so these clips could not be labeled and were dropped; this left 130 scored clips (99 fall, 31 ADL) from the fully annotated Home (60 clips) and Coffee-room (70 clips) environments. Because the exclusion follows annotation availability for whole environments rather than any property of individual clips, it is unlikely to introduce outcome-dependent selection bias, although the Le2i results characterize these two annotated home-like environments rather than the full dataset. The datasets are treated as ground truth throughout; their labels are not re-adjudicated.

### Monitoring System and Video Pipeline

The system analyzes short RGB clips with a vision-language model (VLM), gemini-3.5-flash. Each clip is sent as an inline MP4 with native video sampling, and the model returns a structured JSON verdict. A single dedicated prompt (fall_adl_v1) defines the task: a fall is an uncontrolled, rapid loss of balance ending down, on the floor or on furniture, whereas a slow, controlled, and deliberate lowering such as sitting, kneeling, or lying down is not a fall; the model is instructed to judge the moment of descent rather than the subsequent state of a person being on the floor. The full prompt text is reproduced verbatim in Supplementary Information. The prompt and call format reproduce the production pipeline, and the production code was not modified. Figure 1 summarizes the pipeline.

Every clip was standardized with ffmpeg to MP4/H.264, downscaled to a maximum width of 640 px with aspect ratio preserved, uniformly sampled at 5 frames per second, and stripped of audio; image-sequence datasets (URFD) were re-encoded with frame order enforced. The model is informed of the approximately 5 fps sampling rate so that it can reason about the speed of a descent. Clips of 12 s or shorter were analyzed whole, while longer clips were split into 10-second windows with a 5-second stride and analyzed independently. Each window was sent to the model with a strict JSON response schema (fall_detected, confidence in [0, 1], event_start_second, person_on_floor, adl_labels, explanation_short), and confidence values were clamped to [0, 1]. A clip was predicted fall-positive if any of its windows reported a fall with confidence at or above the primary threshold of 0.5; the clip-level confidence was the maximum window confidence. This any-window rule reflects the objective of detecting a fall wherever it occurs within a longer recording. Its corollary is that the number of opportunities for a false alarm grows with clip length, so specificity is best interpreted per clip rather than per unit of time.

### Evaluation Metrics and Statistical Analysis

Predictions and metrics are computed at the clip (video) level, one fall or non-fall decision per clip, against each dataset’s ground-truth labels at the primary threshold of 0.5. For falls, a true positive (TP) is a real fall correctly detected, a false positive (FP) a non-fall flagged as a fall, a true negative (TN) a non-fall correctly cleared, and a false negative (FN) a real fall missed. The reported quantities are sensitivity, specificity, precision (PPV), negative predictive value (NPV), F1, and accuracy. The decision threshold was fixed in advance at 0.5; a threshold sweep was computed for transparency only and is treated as post hoc.

#### Ethical Considerations

Ethical review and approval were not required for this study as it uses only previously published, publicly available, de-identified benchmark datasets and involved no new data collection from human participants. The three datasets are distributed by their original custodians under their respective licenses and were not redistributed as part of this work.

## Data Availability

The three datasets analyzed in this study are publicly available from their original sources under their respective licenses: UR Fall Detection, Le2i/IMViA, and GMDCSA-24. The datasets are not redistributed here. Further details are available from the corresponding author on reasonable request.

## Acknowledgements

The authors thank the custodians of the UR Fall Detection, Le2i/IMViA, and GMDCSA-24 datasets for making these benchmarks publicly available.

## Funding

The authors declare that no financial support was received for the research or publication of this article.

## Competing interests

None declared.

## Data availability

The three datasets analyzed in this study are publicly available from their original sources under their respective licenses: UR Fall Detection (fenix.ur.edu.pl/~mkepski/ds/uf.html), Le2i/IMViA, and GMDCSA-24 (ScienceDirect). The benchmark code and configuration (datasets, preprocessing at maximum width 640 and approximately 5 fps in H.264, model gemini-3.5-flash, prompt fall_adl_v1, windowing of 10 s and 5 s with whole clips at or below 12 s, and threshold 0.5) are declared in a versioned configuration file and snapshotted with the SHA-256 of the exact prompt text for every run. The datasets are not redistributed here. Further details are available from the corresponding author on reasonable request.

## Code availability

The benchmark configuration, preprocessing parameters, windowing scheme, and decision threshold are declared in a versioned configuration file, and the exact prompt text is recorded by SHA-256 hash for every run. Code is available from the corresponding author on reasonable request.

## Author contributions

SC and AD conceived the study, designed and implemented the benchmark, curated the datasets, analyzed the data, and drafted the manuscript. JNT contributed clinical interpretation of the care-setting application and critical revision of the manuscript. ET and NS contributed to technical review of the evaluation design and critical revision. TX and AS contributed to technical review. TV contributed clinical review. EA and KLF supervised the work and provided critical revision for important intellectual content. All authors reviewed and approved the final manuscript.

## Supplementary Information: Benchmark Prompt (fall_adl_v1)

You are analyzing a short indoor video clip to decide whether a person falls.

Define a fall as an unintentional, uncontrolled descent of a person to the floor or ground, such as a trip, slip, stumble, or collapse. Deliberate, controlled movements such as sitting down, lying down, kneeling, or bending are not falls, and a person who is already on the floor with no descent shown is not a fall. Use your own visual reasoning to judge whether the descent is accidental and uncontrolled, rather than applying fixed rules. Also note any visible activities of daily living.

Return only a JSON object, with no text outside it, using this schema:

{

“fall_detected”: true or false,

“confidence”: number from 0 to 1,

“event_start_second”: number or null,

“person_on_floor”: true or false,

“adl_labels”: [“string”],

“explanation_short”: “brief reason, under 25 words”

}

## Notes

### Competing Interest Statement

The authors have declared no competing interest.

### Author Declarations

The study used ONLY openly available human data that were publicly available before the initiation of the study. The data were originally located at: UR Fall Detection Dataset (https://fenix.ur.edu.pl/~mkepski/ds/uf.html); GMDCSA-24 (https://doi.org/10.5281/zenodo.12921216); Le2i/IMViA fall detection dataset (https://www.kaggle.com/datasets/tuyenldvn/falldataset-imvia).

